# Integrated Genetic and Methylation Profiling of Nipple Aspirate Fluid Cell-Free DNA

**DOI:** 10.64898/2026.11.30.26369230

**Authors:** Jing Li, Minsun Jeon, Sihan Zhang, Linglin Xie, Edward Sauter, Ke K. Zhang

## Abstract

Nipple aspirate fluid (NAF) provides a breast-proximal source of cell-free DNA (cfDNA). In this proof-of-concept study, we tested whether biomodal sequencing could recover linked sequence and modified-cytosine (modC) measurements in four NAF cfDNA samples, two from participants with breast cancer and two classified as normal. We characterized sequencing performance, exploratory cancer-normal methylation differences, and allele-specific methylation (ASM), and compared selected CpG measurements with public breast tissue data.

Mean depth at covered CpGs in the deep-sequencing reports ranged from 6.29- to 10.14-fold. Among 19,684 shared CpG-associated loci, 2,255 passed the read-level false-discovery rate (FDR) threshold of 0.05. Within-sample analysis identified 540,207 conservative ASM calls across the four libraries. CpG-loss loci had more negative alternate-minus-reference methylation differences than CpG-gain loci. No SNV showed a significant cancer-normal difference in ASM in a sample-level exact permutation analysis of 7,156 evaluable SNVs.

Biomodal and TCGA-BRCA cancer/tumor-minus-normal methylation differences were positively associated at 534 identical CpG coordinates near significant ASM SNVs (Spearman rho = 0.47; R-squared = 0.28). A shared CpG near HOXD13 showed higher methylation in both datasets. These findings provide proof of concept for linked profiling in NAF cfDNA and nominate loci for follow-up. They do not establish diagnostic performance, replicate allele-specific effects, or support causal claims.

## 1 Introduction

Breast cancer screening and risk assessment remain limited by imperfect sensitivity, variable performance in dense breasts, and the difficulty of detecting biologically informative changes before a lesion is clinically apparent. Liquid-biopsy approaches based on plasma cfDNA are attractive, but early-stage breast tumors may contribute only a small fraction of DNA to the circulation. NAF can be collected nonoperatively from the ductal system, where most breast cancers arise, and therefore provides a breast-proximal biospecimen that may enrich local molecular signals. NAF sampling has been shown to be feasible in most eligible participants, and cytologic or molecular abnormalities in NAF have been associated with breast cancer risk and disease status [1].

DNA methylation is a particularly promising biomarker class because epigenetic dysregulation occurs early in carcinogenesis and can be measured in small quantities of cell-free or cell-associated DNA. Targeted studies have detected breast cancer-associated promoter hypermethylation in NAF, including concordant signals between tumor tissue and matched aspirate fluid [2–4]. Plasma cfDNA methylation classifiers have also achieved high discriminatory performance in larger breast cancer cohorts [5]. These observations support the biological relevance of methylation but do not address how local sequence variation and methylation interact on the same DNA molecules.

Biomodal sequencing uses a paired-base decoding strategy to recover canonical genetic bases together with modified cytosine information in one workflow and on the same molecule [6]. This property creates an opportunity to examine allele-specific methylation and to identify variants that create or disrupt CpG dinucleotides. Such events are biologically interpretable: loss of a CpG removes a substrate for cytosine modification, whereas CpG gain creates a potential methylation site whose state may depend on local chromatin and cell context. Integrating these signals with cancer-gene resources and sequence-based functional prediction may help prioritize variants that would be missed by mutation-only or methylation-only analyses.

We designed this proof-of-concept study to determine whether linked sequence and modified-cytosine profiling was technically feasible in four NAF cfDNA libraries. We characterized coverage and methylation, screened germline variant calls and allele-specific methylation, and used AlphaGenome 2 to prioritize candidate effects. We also asked whether cancer-normal methylation differences at shared CpGs agreed in direction with those in TCGA breast tissue. The aim was to establish a workflow and identify candidates for validation, not to estimate how well NAF cfDNA distinguishes cancer from normal.

## 2 Materials and Methods

### 2.1 Study design and NAF processing

Four NAF cfDNA libraries were selected from an existing NAF biorepository: two from participants classified as having breast cancer and two classified as normal. The cancer samples had recorded risk scores of 7; the normal samples had scores of 3 and 0. NAF was collected in capillaries, and extracted cfDNA was prepared and indexed using the biomodal duet +modC workflow (Figure 1). The hairpin-linked strand-copy chemistry and paired-base resolution preserve the canonical sequence with modified-cytosine annotations on the same resolved read [6]. The +modC assay does not distinguish 5-methylcytosine from 5-hydroxymethylcytosine.

**Figure 1.**
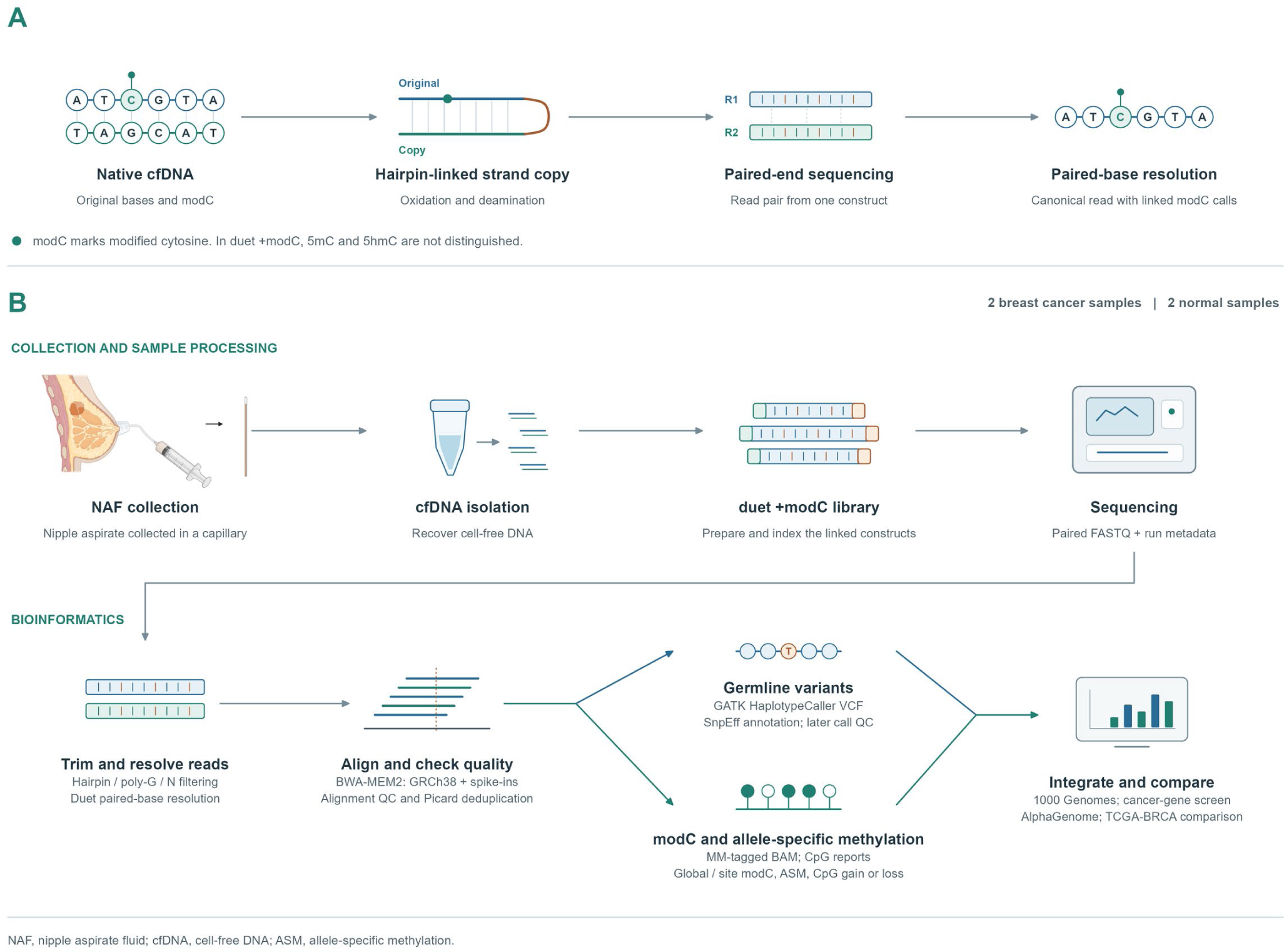
Joint sequence and modified-cytosine profiling of nipple aspirate fluid cell-free DNA. (A) Biomodal duet +modC chemistry uses a hairpin-linked strand copy and oxidation/deamination before paired-end sequencing. Read resolution returns a canonical sequence with linked modified-cytosine annotations. The schematic is conceptual and not a base-pair decoding key. The +modC chemistry does not distinguish 5mC from 5hmC. (B) NAF was collected from two breast cancer and two normal samples. cfDNA was isolated, prepared using duet +modC chemistry, indexed, and sequenced. Paired FASTQ reads were trimmed and resolved, aligned to GRCh38 and spike-in controls, and deduplicated. GATK germline variants were annotated with SnpEff; the later reanalysis reviewed call quality and compared retained variants with 1000 Genomes. The original SnpEff matching did not apply a separate hard-filtering or VQSR step. Modified-cytosine and ASM analyses used the aligned data and CpG reports, followed by integrated cancer-gene, AlphaGenome, and TCGA-BRCA comparisons. Chemistry and primary pipeline references: biomodal +modC Laboratory User Guide v1.3 and Bioinformatics Data Interpretation Guide v3.0. NAF collection artwork reproduced from slide 23 of “61325_Lab meeting.pptx”; the slide credits BioRender.

The analyzed files did not establish the cfDNA input mass, exact kit lot or sequencing platform details, or complete participant-level clinical annotations. These details and the institutional review board and consent information require confirmation from study records.

### 2.2 Read processing and sequencing quality

Paired FASTQ files and run metadata were processed with the biomodal pipeline, including hairpin, poly-G and ambiguous-base filtering; paired-base resolution; and BWA-MEM2 alignment to GRCh38.p13 and spike-in references. MAPQ-zero and supplementary alignments were removed, and duplicate reads were removed with Picard. Outputs included modified-base-tagged BAMs, CpG cytosine reports, germline calls and ASM reports (Figure 1).

We summarized genome-wide mapping and depth separately from coverage at cytosines in the deep-sequencing CpG reports. At covered CpG cytosines, depth was the number of modified plus unmodified observations; means were also summarized in 5-Mb bins on chromosomes 1-22, X and Y.

We classified CpG observations by overlap with UCSC hg38 knownGene transcript bodies, strand-aware 5-kb upstream regions outside gene bodies, or intergenic regions. A fragment spanning multiple cytosines can contribute more than one observation. Global CpG modC was the number of modified observations divided by all modified and unmodified CpG observations. Methylated lambda and unmethylated pUC19 spike-ins provided estimates of genetic accuracy and modC sensitivity and specificity (Figure 2).

**Figure 2.**
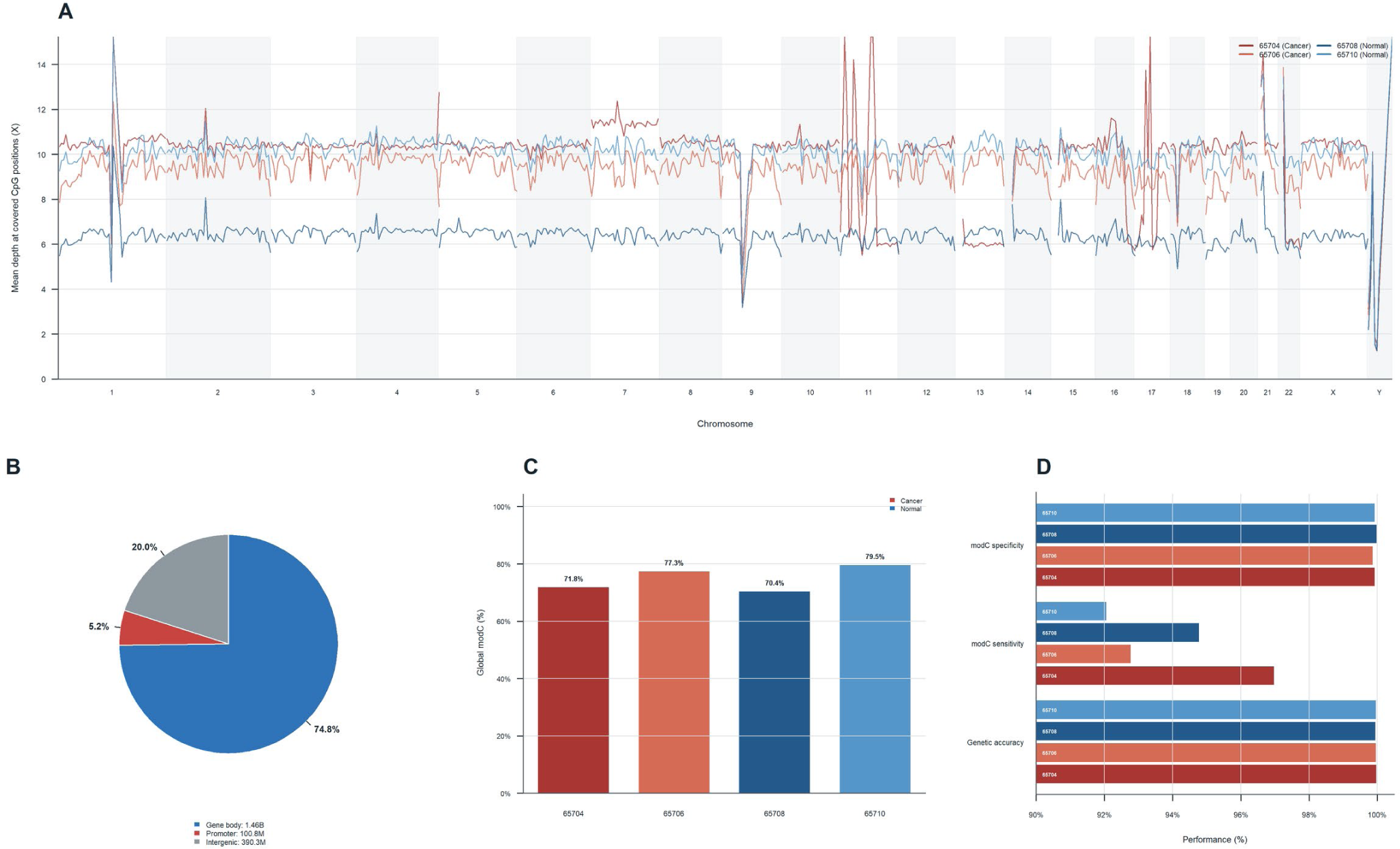
CpG coverage, global modC levels, and assay performance. (A) Mean modified-plus-unmodified CpG call depth from the deep-sequencing cytosine reports in 5-Mb bins on a continuous chromosome 1-22, X, and Y axis. Lines represent individual samples. This position-resolved panel is restricted to covered CpG cytosines and should not be interpreted as base-by-base whole-genome coverage. Mean depths at covered CpG cytosines were 10.14X, 9.23X, 6.29X, 10.07X for KEZ-65704, KEZ-65706, KEZ-65708, and KEZ-65710, respectively; the pooled value was 8.94X. For readability, displayed bin means were capped at 15.2X (the 99.5th percentile plus 10%); uncapped values are retained in the source table. (B) Distribution of CpG-overlapping read observations pooled across all four samples among UCSC hg38 knownGene transcript bodies, strand-aware 5-kb promoter/upstream regions outside transcript bodies, and intergenic regions. Counts are cytosine-level read observations and are not unique aligned fragments because a read can overlap multiple CpGs. (C) Read-level global modC percentages, calculated as modified CpG observations divided by modified plus unmodified CpG observations, were 71.78%, 77.32%, 70.41%, 79.52% for KEZ-65704, KEZ-65706, KEZ-65708, and KEZ-65710, respectively. (D) Grouped horizontal bars show overall genetic accuracy on lambda DNA and modified-cytosine sensitivity and specificity estimated from lambda and pUC19 spike-in controls, respectively.

### 2.3 Cancer-normal methylation and representative loci

We compared pooled modified and unmodified counts at CpG-associated loci measurable in all four libraries using two-sided Fisher exact tests with Benjamini-Hochberg (BH) adjustment [11]. An FDR below 0.05 and an absolute cancer-minus-normal difference greater than 0.10 defined a directional hit for display. We plotted minus log2 of the unadjusted P value and annotated significant loci as gene-body, promoter (within 5 kb upstream of a transcription start site) or intergenic. These tests treat reads as observations and are not patient-level tests.

We retained the original 50-gene methylation heatmap and summarized representative local CpG profiles for SLC25A22, IFNL4 and ERCC1. Complementary-strand calls were combined into CpG dyads. Candidate 1.5-kb windows contained at least eight tested sites; a site required at least ten pooled observations per group. Highlighted CpGs showed at least a 20-percentage-point increase in the cancer samples and within-gene BH FDR below 0.05. The three displayed loci were selected by local effect patterns and visual review.

### 2.4 Germline calls, population overlap and burden screens

GATK HaplotypeCaller germline VCFs were annotated with SnpEff [7]. The original ANN-based tables did not use a separate hard-filtering or VQSR step. The reanalysis accepted FILTER of ‘.’ or ‘PASS’, QUAL and genotype quality at least 30, and depth at least 15, except for KEZ-65708, for which the minimum depth was 10. We matched retained alleles by chromosome, position, reference and alternate on GRCh38 to an autosomal 1000 Genomes common-SNP subset with allele frequency above 5% [8]. An unmatched allele was not necessarily rare, novel or somatic. We grouped distinct nonmatching alleles by coordinate using the following precedence: exon (including untranslated and noncoding exons), transcript-body intron, strand-aware 5-kb upstream, strand-aware 5-kb downstream, and intergenic.

For the gene-level screen, we retained QC-passing variants with primary SnpEff impact HIGH and an exact primary gene-symbol match to a 1,200-gene cancer panel assembled from curated resources [9,10]. The 1000 Genomes exclusion was not applied. For each gene, we averaged variant depth within each sample, assigned zero for samples lacking a qualifying call, and averaged and rounded the sample-level means in each group. Two-sided Fisher tests used a synthetic denominator of 5,000 per group and a 0.5 continuity correction for the odds ratio (OR). OR > 1 was a directional criterion, not a significance threshold; OR > 14 defined the higher-OR subset. The Q-Q plot recalculates expected values within the displayed directional subset.

A separate variant-level screen used 11,998 nonredundant QC-retained alleles unmatched to the 1000 Genomes comparison subset. We applied an analogous depth-proxy Fisher test and BH correction across the tested variants, selecting OR > 14 and FDR < 0.05. Presence in both cancer libraries was an additional recurrence criterion for the prediction shortlist. These depth proxies are not participant counts, and unmatched calls are not confirmed somatic variants.

### 2.5 Allele-specific methylation and CpG gain or loss

ASM effects were calculated within each sample as the alternate-allele minus reference-allele modified fraction. Evaluable records had vendor status PASS or LOW_METH_DIFF, at least six reads and at least one CpG observation per allele, and an available test P value. Conservative calls required a methylation state of OTHER, an absolute effect of at least 0.30 and BH FDR below 0.05 across evaluable records within that sample. Significant records were collapsed across samples to summarize recurrence, without requiring direction concordance. The substitution-composition panel uses significant sample-level A, C, G and T substitution records; the rate columns average the four sample-specific rates.

Variants were classified by whether their allele sequence disrupted a reference CpG, created an alternate CpG, did both, or did neither. We summarized sample-specific means and standard deviations of alternate-minus-reference methylation for gain-only and loss-only loci. Separately, we combined complementary strands for covered CpGs with at least five observations in each sample, calculated equal-sample-weight cancer-minus-normal methylation, and averaged the absolute difference in 25-bp bins within 250 bp of the nearest localized significant ASM variant. This distance analysis does not measure allele-specific differences.

To test whether ASM itself differed between cancer and normal, we matched single-coordinate SNVs significant within at least one sample and evaluable across all four. We compared the group means of sample-level signed ASM effects using all six assignments of two samples to each group and applied BH correction. For local cancer-panel CpG profiles, pooled-read Fisher tests, BH adjustment across unique tested CpGs, an absolute cancer-normal difference of at least 15 percentage points, and separation of both cancer samples from both normal samples were used to prioritize examples. The HOXD13 panel plots all adequately covered CpGs in its 250-bp flanks, not just the selected CpG.

### 2.6 Sequence-based functional predictions

We used AlphaGenome 2 to score alternate-versus-reference effects in breast epithelium [12,13]. In the HIGH-impact, cancer-only set, 28 scored variants represented the 26 genes with OR > 14. For each variant, the ChIP-TF summary was the mean signed score over 911 tracks representing 777 transcription factors. Methylation scores were averaged between WGBS and snmC-seq3 tracks per CpG, and the CpG with the largest absolute mean score defined the signed peak. The two model readouts have different definitions and do not identify a specific bound factor.

For the broader recurrent 376-variant shortlist, we used the same methylation scoring rule and displayed the 15 highest predicted increases and 15 largest predicted decreases. These predictions were not used as evidence of somatic origin, pathogenicity or measured methylation effects.

### 2.7 External comparison with TCGA-BRCA

We used the GDC TCGA-BRCA publication methylation archive (BRCA.methylation.27k.450k.txt) [14] and the HM450 GRCh38 GENCODE v36 probe annotation [15]. Reference-strand CpG cytosine coordinates were harmonized to one-based GRCh38. We retained shared CpGs within 250 bp of a single-coordinate significant ASM SNV when each Biomodal sample had at least five observations and each TCGA group had at least ten measured beta values for the probe. The Biomodal contrast equally weighted the two participants per group; the TCGA group contrast used primary tumors and adjacent normals (up to 813 and 124, respectively). We summarized cross-cohort agreement with Spearman correlation, direction agreement excluding exact zeros, and ordinary least-squares regression of TCGA on Biomodal differences.

For patients with matched tumor and adjacent normal methylation, we calculated paired differences per CpG and clustered CpGs and patient pairs using Euclidean distance and Ward linkage. We identified the small top branch of the CpG dendrogram and mapped its probes to annotated gene symbols, counting each gene once. TCGA-BRCA RNA-seq was obtained from the UCSC Xena HiSeqV2 dataset [16]. We intersected patients with both RNA-seq and methylation pairs and computed tumor-minus-normal differences in the supplied log2 normalized expression values. For gene-level expression tests, paired t tests were adjusted across the 482 mapped expression genes. At the shared HOXD13 CpG, we calculated a paired mean and 95% t confidence interval. These TCGA comparisons address CpG methylation in bulk breast tissue, not genotype or allele-specific methylation.

### 2.8 Statistical reporting

Analyses were conducted in R 4.5.3 and Python 3. Read-level P values and model-derived scores were used for descriptive or exploratory prioritization. Patient-level inference was restricted to tests with participants as the units of replication. The four-sample NAF data were insufficient to estimate diagnostic accuracy or reliable adjusted cancer-normal associations.

## 3 Results

### 3.1 Sequencing performance of the four NAF libraries

Linked sequence and modified-cytosine data were recovered from all four NAF libraries (Figure 1; Table 1). The libraries yielded 1.81-6.69 million genome-mapped read pairs and had mean depth among covered CpG cytosines in the deep-sequencing reports ranged from 6.29- to 10.14-fold (pooled mean, 8.94-fold; Figure 2A). These denominators describe different coverage metrics.

**Table 1.**
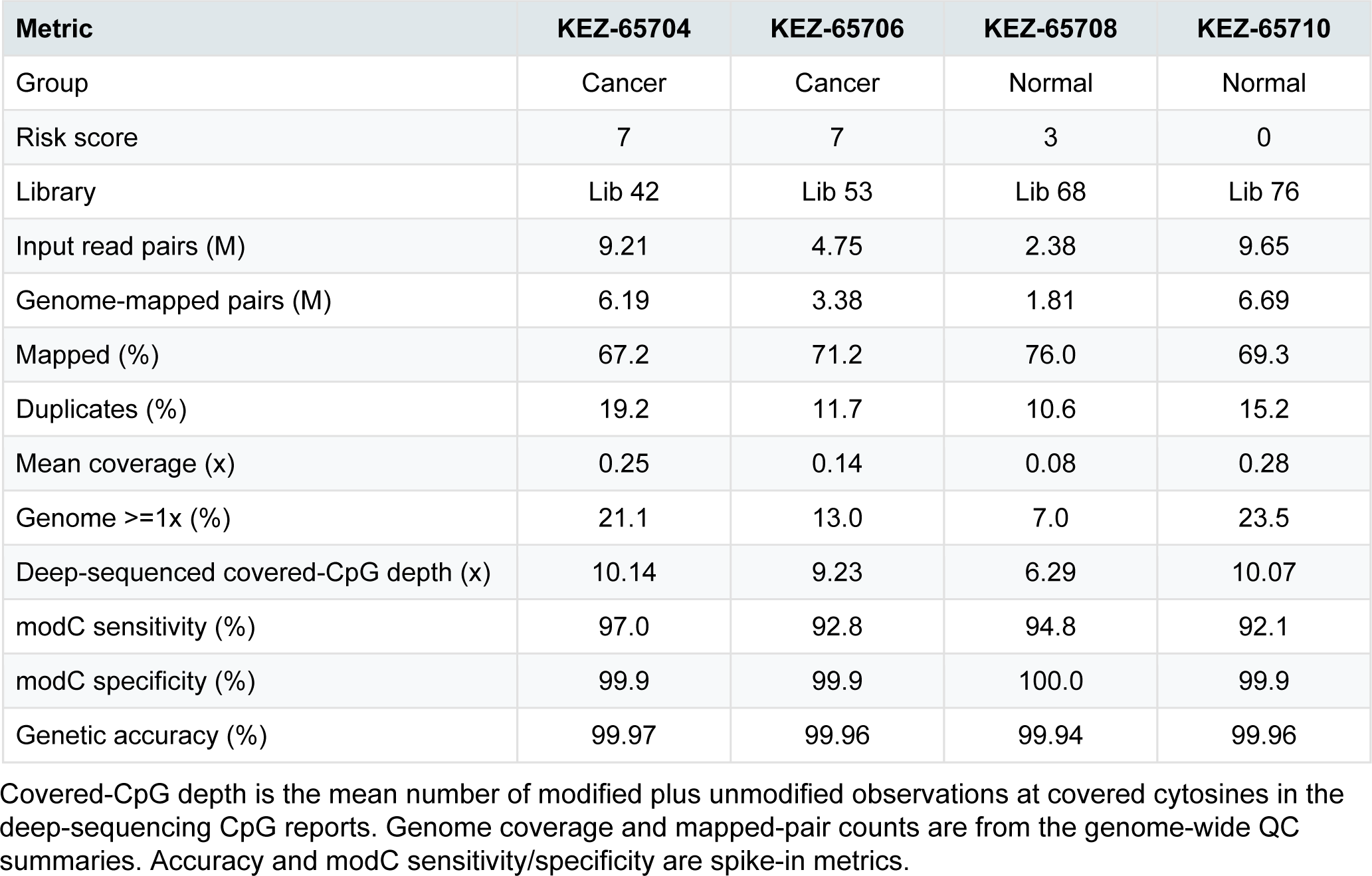
NAF cfDNA samples and sequencing quality.

| **Metric** | **KEZ-65704** | **KEZ-65706** | **KEZ-65708** | **KEZ-65710** |
|---|---|---|---|---|
| Group | Cancer | Cancer | Normal | Normal |
| Risk score | 7 | 7 | 3 | 0 |
| Library | Lib 42 | Lib 53 | Lib 68 | Lib 76 |
| Input read pairs (M) | 9.21 | 4.75 | 2.38 | 9.65 |
| Genome-mapped pairs (M) | 6.19 | 3.38 | 1.81 | 6.69 |
| Mapped (%) | 67.2 | 71.2 | 76.0 | 69.3 |
| Duplicates (%) | 19.2 | 11.7 | 10.6 | 15.2 |
| Mean coverage (x) | 0.25 | 0.14 | 0.08 | 0.28 |
| Genome >=1x (%) | 21.1 | 13.0 | 7.0 | 23.5 |
| Deep-sequenced covered-CpG depth (x) | 10.14 | 9.23 | 6.29 | 10.07 |
| modC sensitivity (%) | 97.0 | 92.8 | 94.8 | 92.1 |
| modC specificity (%) | 99.9 | 99.9 | 100.0 | 99.9 |
| Genetic accuracy (%) | 99.97 | 99.96 | 99.94 | 99.96 |

Covered-CpG depth is the mean number of modified plus unmodified observations at covered cytosines in the deep-sequencing CpG reports. Genome coverage and mapped-pair counts are from the genome-wide QC summaries. Accuracy and modC sensitivity/specificity are spike-in metrics.

Of the pooled CpG-overlapping observations, 74.8% were in gene bodies, 5.2% in upstream promoter regions and 20.0% intergenic (Figure 2B). Read-level CpG modC fractions ranged from 70.41% to 79.52% (Figure 2C). The spike-in controls yielded genetic accuracy of 99.94-99.97%, modC sensitivity of 92.1-97.0%, and modC specificity of 99.9-100.0% (Figure 2D). These were analytical control metrics, not clinical sensitivity or specificity.

### 3.2 Shared CpG and local methylation patterns

Of 19,684 shared CpG-associated loci, 2,255 met the read-level FDR cutoff. The cancer-minus-normal difference exceeded 10 percentage points at 454 loci and was below minus 10 points at 1,544; the remaining 257 had smaller absolute differences (Figure 3A,B). The 2,255 loci included 1,284 intergenic, 833 gene-body and 138 promoter loci (Figure 3C). Shared-locus PCA and heatmap patterns showed substantial sample heterogeneity (Supplementary Figure S1).

**Figure 3.**
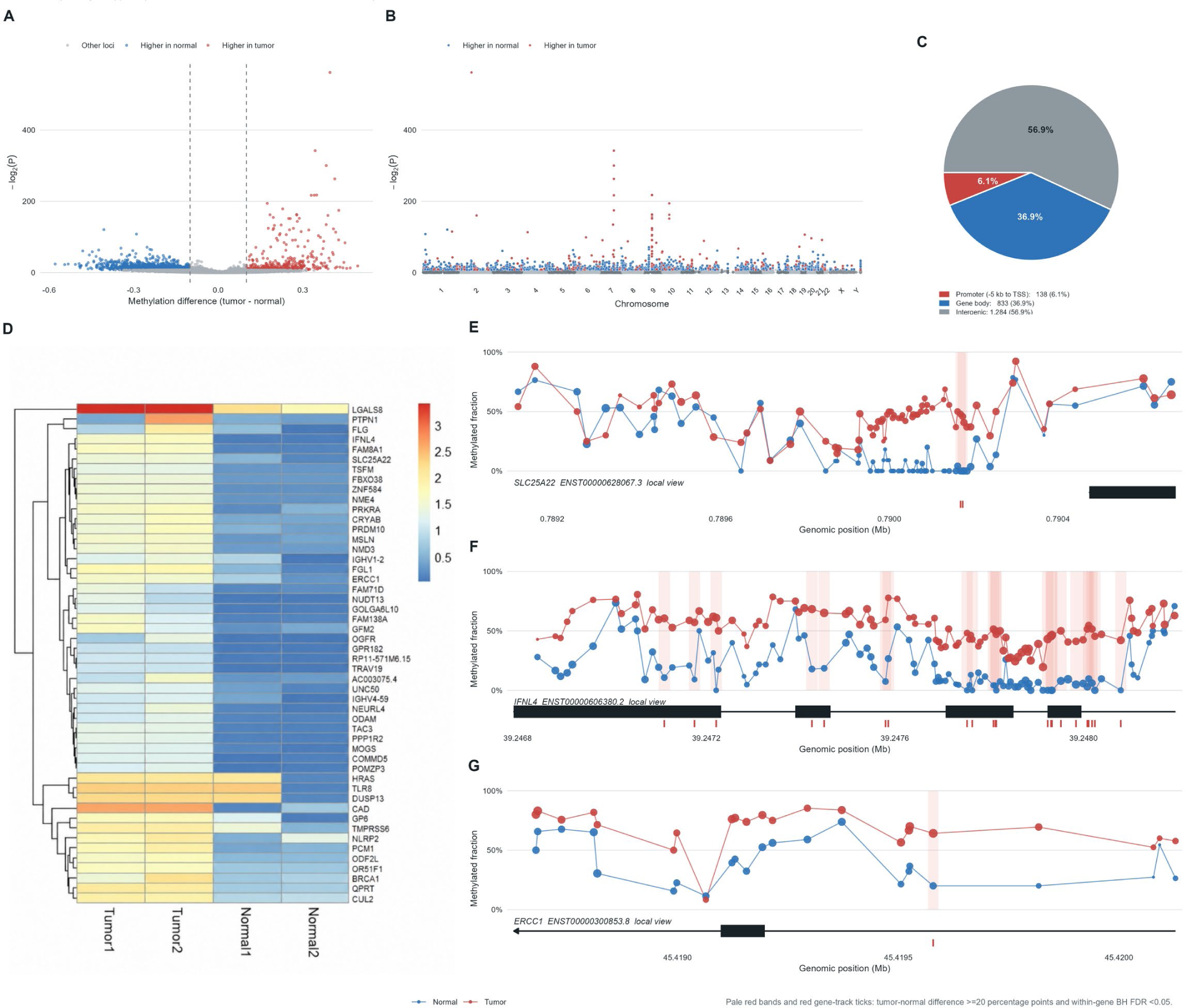
Genome-wide and locus-level tumor-associated DNA methylation patterns in biomodal nipple aspirate fluid cell-free DNA. (A) CpG-level volcano plot comparing pooled tumor and normal read counts; the y-axis is -log2(P), and dashed vertical lines indicate an absolute methylation-fraction difference of 0.10. Red and blue points identify FDR-significant loci with higher methylation in tumor and normal samples, respectively. (B) Positions and -log2(P) values of shared CpG-associated loci on canonical chromosomes 1-22, X, and Y, with FDR-significant loci highlighted by direction. (C) Pie-chart annotation of 2,255 FDR-significant loci as promoter, gene-body, or intergenic CpGs. (D) Original heatmap of 50 genes with higher methylation in the tumor samples. (E-G) Representative SLC25A22, IFNL4, ERCC1 loci, respectively. Points show pooled methylated fractions from CpG-level modified and unmodified read counts in two tumor and two normal samples; point size reflects pooled depth. Each locus panel displays a selected 1.5-kb tumor-hypermethylated window and the corresponding portion of a representative hg38 UCSC knownGene transcript. Pale red bands and red ticks identify CpGs with a tumor-minus-normal methylation difference of at least 20 percentage points and within-gene Benjamini-Hochberg FDR below 0.05. The comparisons are exploratory because each group contains two samples and pooled read counts do not provide replicated subject-level inference.

The retained 50-gene methylation heatmap provided context for three local examples (Figure 3D-G). IFNL4 showed the most sustained cancer-higher signal, with 22 highlighted CpGs and a maximum difference of 61.0 percentage points. SLC25A22 and ERCC1 showed smaller clusters of qualifying CpGs, with maximum differences of 47.8 and 44.2 points, respectively. These selected windows summarize pooled CpG measurements, not whole-gene methylation states.

### 3.3 Variant annotation and cancer-panel prioritization

Each germline VCF contained approximately 4.37-4.59 million calls. Exact 1000 Genomes overlap was calculated separately for each sample (Figure 4A). Of 2,912,032 distinct nonmatching alleles, 62.2% were intronic, 23.8% intergenic, 5.5% exonic, 4.7% promoter/upstream and 3.8% downstream (Figure 4B). The comparison excludes rare alleles, indels and sex-chromosome variants, limiting interpretation of nonmatches.

**Figure 4.**
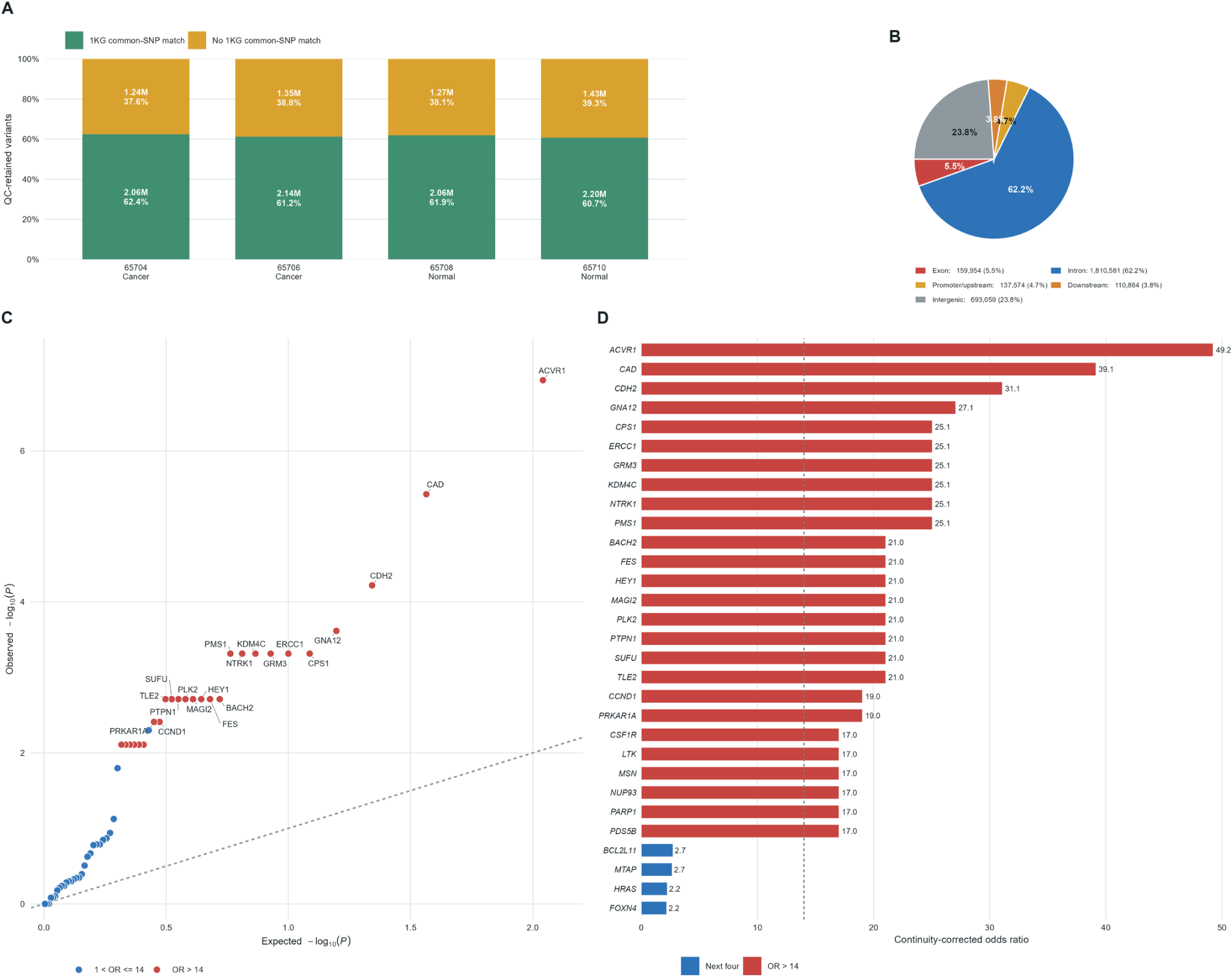
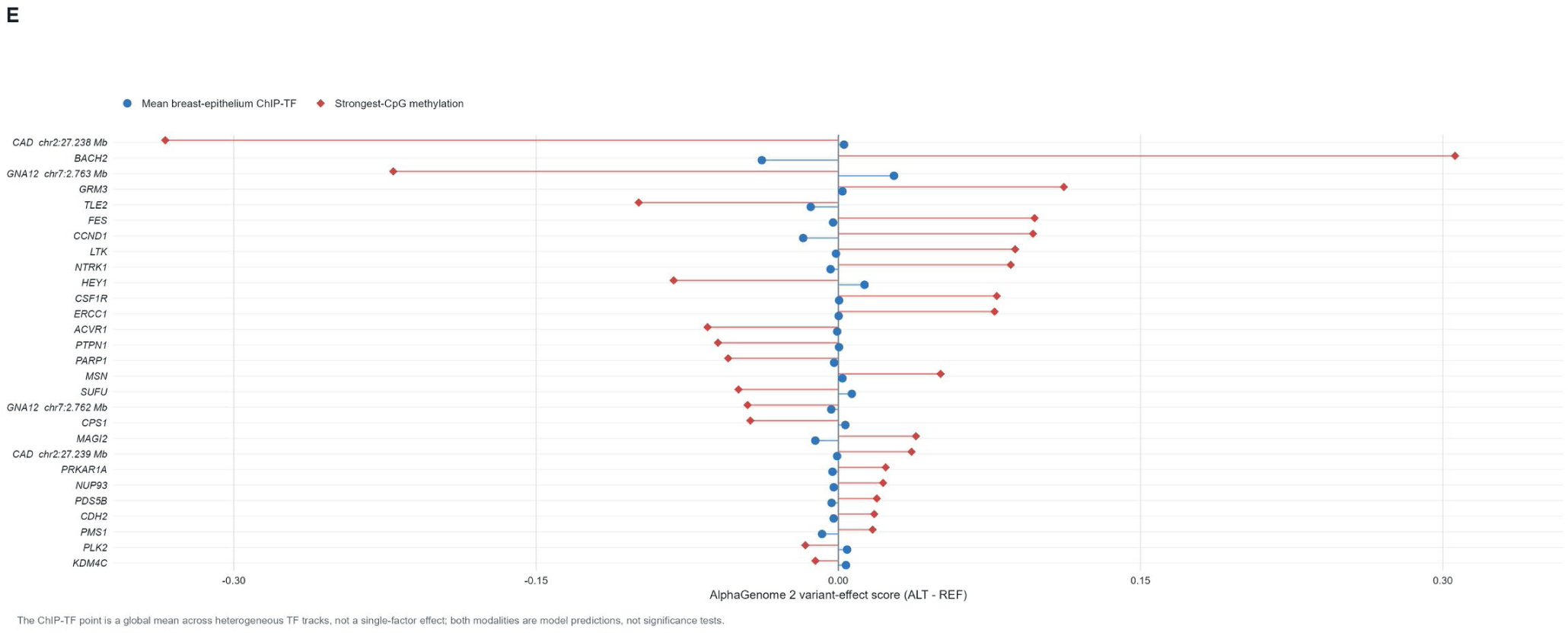
Genetic variant landscape and functional prioritization. (A) Sample-level exact overlaps with the autosomal 1000 Genomes common-SNP comparison set. (B) Coordinate-based transcript-region annotations for 2,912,032 distinct nonmatching alleles. (C) Q-Q plot of 55 genes with OR > 1 in the HIGH-impact depth-proxy screen. (D) Odds ratios for the top 30 genes; the 26 with OR > 14 are red. Panels C and D retain 1000 Genomes matches and are not patient-level tests. (E) Signed AlphaGenome 2 predictions for 28 cancer-only HIGH-impact variants. Blue denotes mean ChIP-TF effects across breast-epithelium tracks; red denotes the strongest CpG methylation score after averaging WGBS and snmC-seq3 predictions. These readouts have different model definitions and are not experimental measurements.

The HIGH-impact gene-level screen evaluated 115 genes. Of these, 55 had a directional OR > 1 and 26 had OR > 14 (Figure 4C,D; Supplementary Table S1). On the separate variant-level screen, 3,529 alleles had OR > 14 and FDR < 0.05; 376 were detected in both cancer samples. Of the 3,529 alleles, 160 mapped to 131 distinct cancer-panel genes. These are exploratory depth-based rankings, not evidence of patient-level enrichment.

For the 28 cancer-only HIGH-impact variants in Figure 4E, predicted ChIP-TF and methylation effects had opposite signs in 20 of 28 cases (71.4%; Pearson r = −0.64; Spearman rho = −0.42). These are comparisons between model outputs and do not establish a mechanism involving transcription-factor occupancy and methylation.

### 3.4 Allele-specific and variant-associated methylation

Of 8,513,408 sample-level heterozygous-SNV records, 3,210,455 were evaluable and 540,207 met the conservative within-sample ASM criteria. Collapsing the calls across samples yielded 417,154 distinct records: 330,282 significant in one sample, 71,354 in two, 13,366 in three and 2,152 in all four (Figure 5A). These recurrence records include some composite calls without a single genomic coordinate. No SNV had a significant cancer-normal difference in ASM among the 7,156 evaluable SNVs tested at the sample level; with two samples per group the smallest attainable two-sided permutation P value was 0.333.

**Figure 5.**
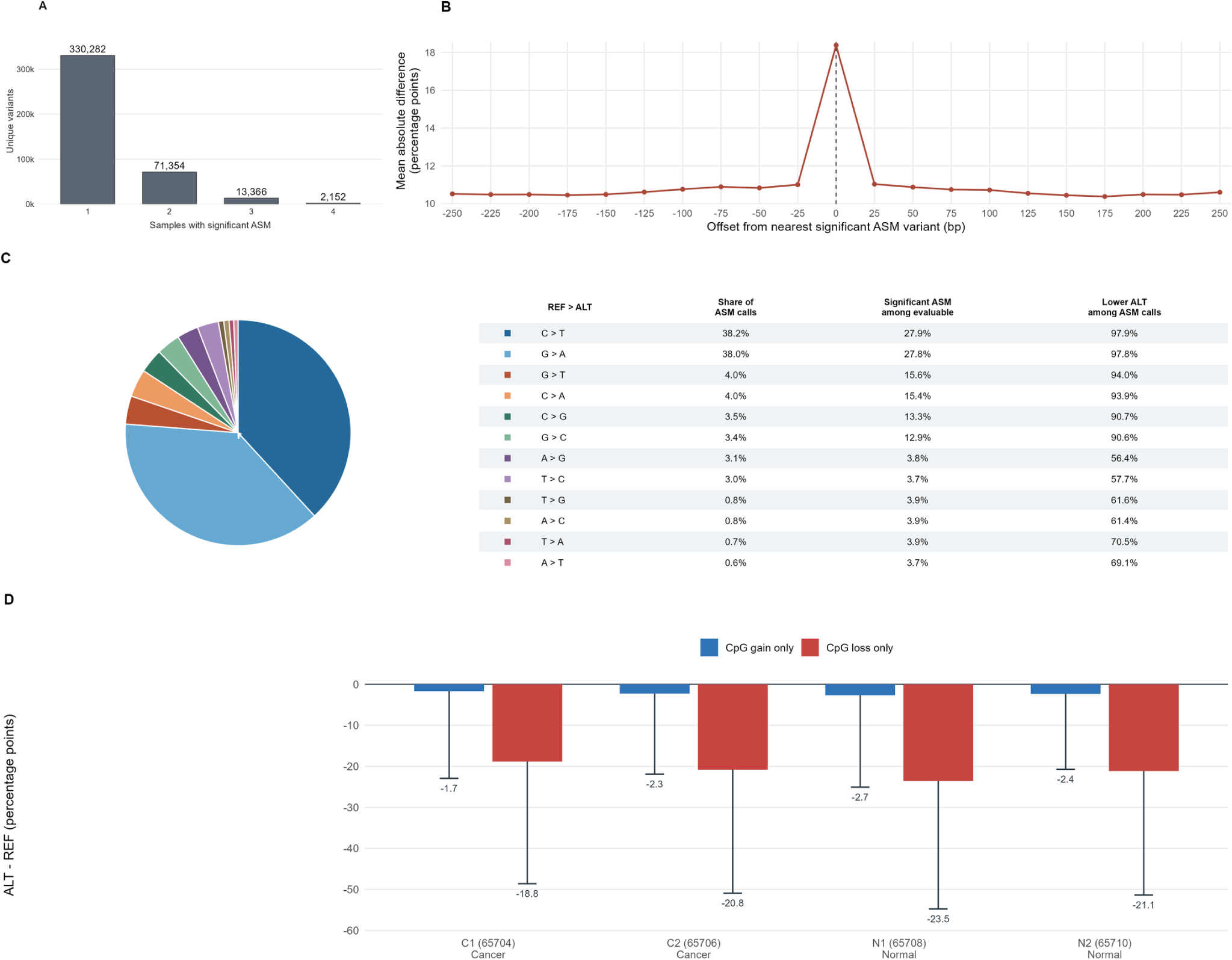
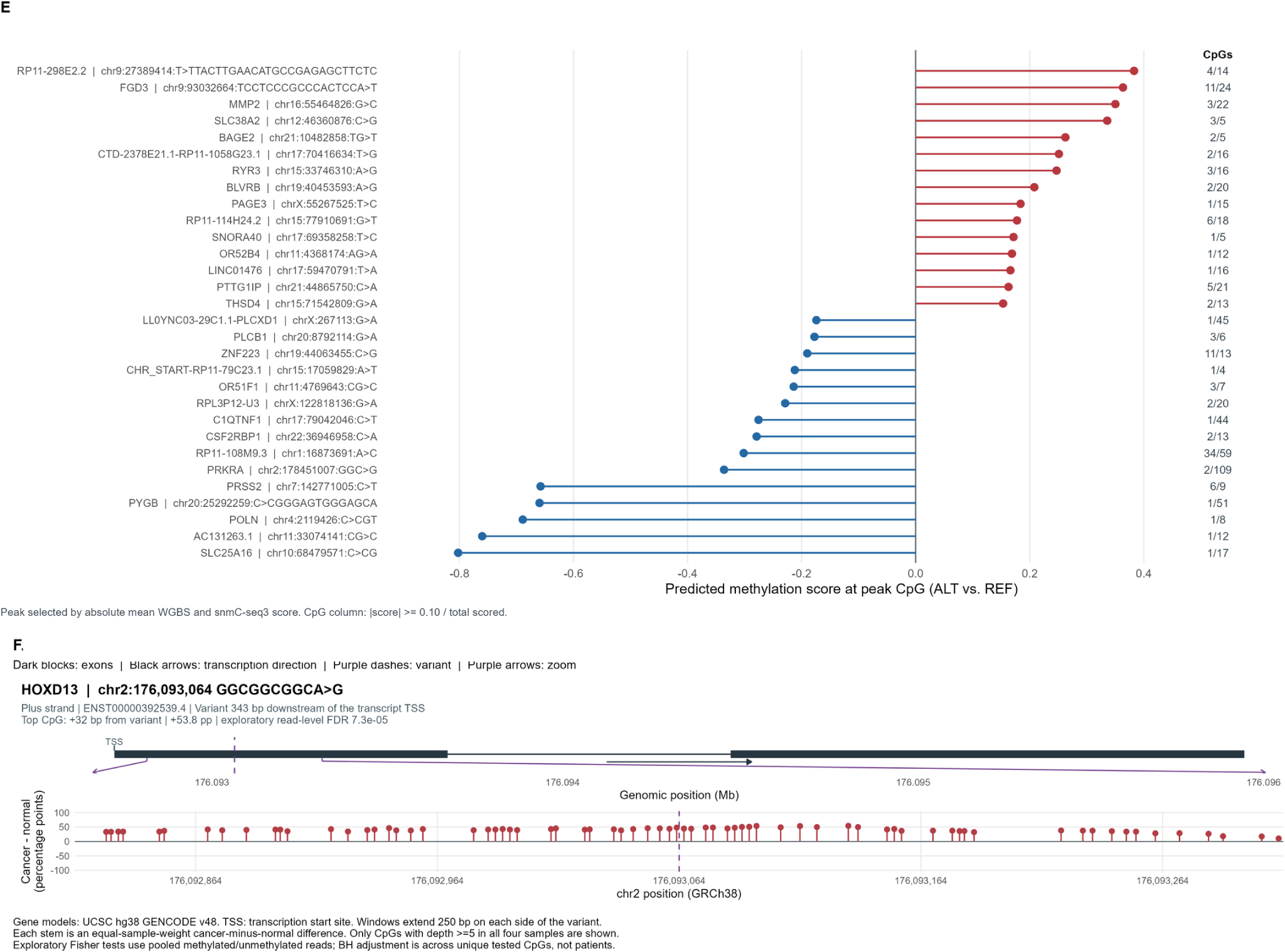
Observed and predicted variant-associated methylation in NAF cfDNA. (A) Number of unique variants meeting the allele-specific methylation (ASM) criteria in one, two, three, or all four samples (absolute ALT-minus-REF methylated CpG fraction >=0.30; within-sample BH FDR <0.05; methylation state OTHER and at least six reads per allele). Recurrence does not require concordant direction. (B) Mean absolute overall CpG methylation difference in 25-bp bins within 250 bp of the nearest significant ASM variant position. Each CpG was assigned once and required at least five observations in each of the four samples. Samples were weighted equally within each group. The absolute cancer-minus-normal difference was calculated at each CpG before averaging, so the curve shows magnitude, not direction or allele-specific methylation. (C) The pie and first percentage column show the pooled composition of significant single-base A, C, G, and T substitution records, not unique variants. The two rate columns average sample-specific percentages: the fraction of evaluable records meeting ASM criteria, and the fraction of significant records with lower ALT methylation, respectively. (D) Mean alternate-minus-reference methylated CpG fraction (percentage points) for gain-only and loss-only loci in each sample. Lower whiskers extend from the mean to the mean minus one standard deviation across loci within each sample and category. Upper whiskers are omitted. (E) Top 15 predicted increases and top 15 decreases among 373 scored variants from the 376-variant shortlist. The peak CpG was selected by absolute mean WGBS and snmC-seq3 score. Counts indicate CpGs with absolute mean score >=0.10 out of all scored CpGs. Scores represent modeled ALT-versus-REF effects, not measured cancer-normal differences. (F) Measured cancer-minus-normal CpG methylation within 250 bp of the indicated HOXD13 variant. Stems show percentage-point differences with equal sample weights and depth >=5 in each sample. Purple arrows bracket the displayed windows. The highlighted CpG statistics use pooled read counts and are exploratory, not patient-level significance or evidence that the nearby variants caused the methylation changes.

The mean absolute cancer-normal methylation difference peaked at 18.4 percentage points in the central distance bin and was approximately 10-11 points in neighboring bins (Figure 5B). C-to-T and G-to-A substitutions accounted for 76.2% of significant single-base substitution records (Figure 5C). Across the four samples, gain-only loci averaged −1.7 to −2.7 percentage points of alternate-minus-reference methylation, whereas loss-only loci averaged −18.8 to −23.5 points (Figure 5D; Supplementary Figure S2).

AlphaGenome 2 returned methylation scores for 373 of the 376 recurrent variants (Figure 5E). The measured HOXD13 example in Figure 5F came from the broader cancer-panel screen, not from AlphaGenome 2: its nine-base deletion was observed in only one cancer library and was not in the recurrent prediction shortlist. Within 250 bp of this variant, the strongest qualifying CpG signal was a 53.8-point cancer-higher difference at a site 32 bp away. The local methylation pattern does not attribute the difference to the deletion.

### 3.5 TCGA-BRCA comparison of methylation and expression

We identified 534 CpGs measured at identical GRCh38 coordinates in NAF cfDNA and TCGA-BRCA tissue within 250 bp of a significant ASM SNV. The cross-cohort differences were positively associated (Spearman rho = 0.475; least-squares slope = 0.309; R-squared = 0.284). Among 517 CpGs with nonzero differences in both datasets, 333 (64.4%) changed in the same direction (Figure 6A). This is an external comparison of overall methylation, not replication of individual ASM calls.

**Figure 6.**
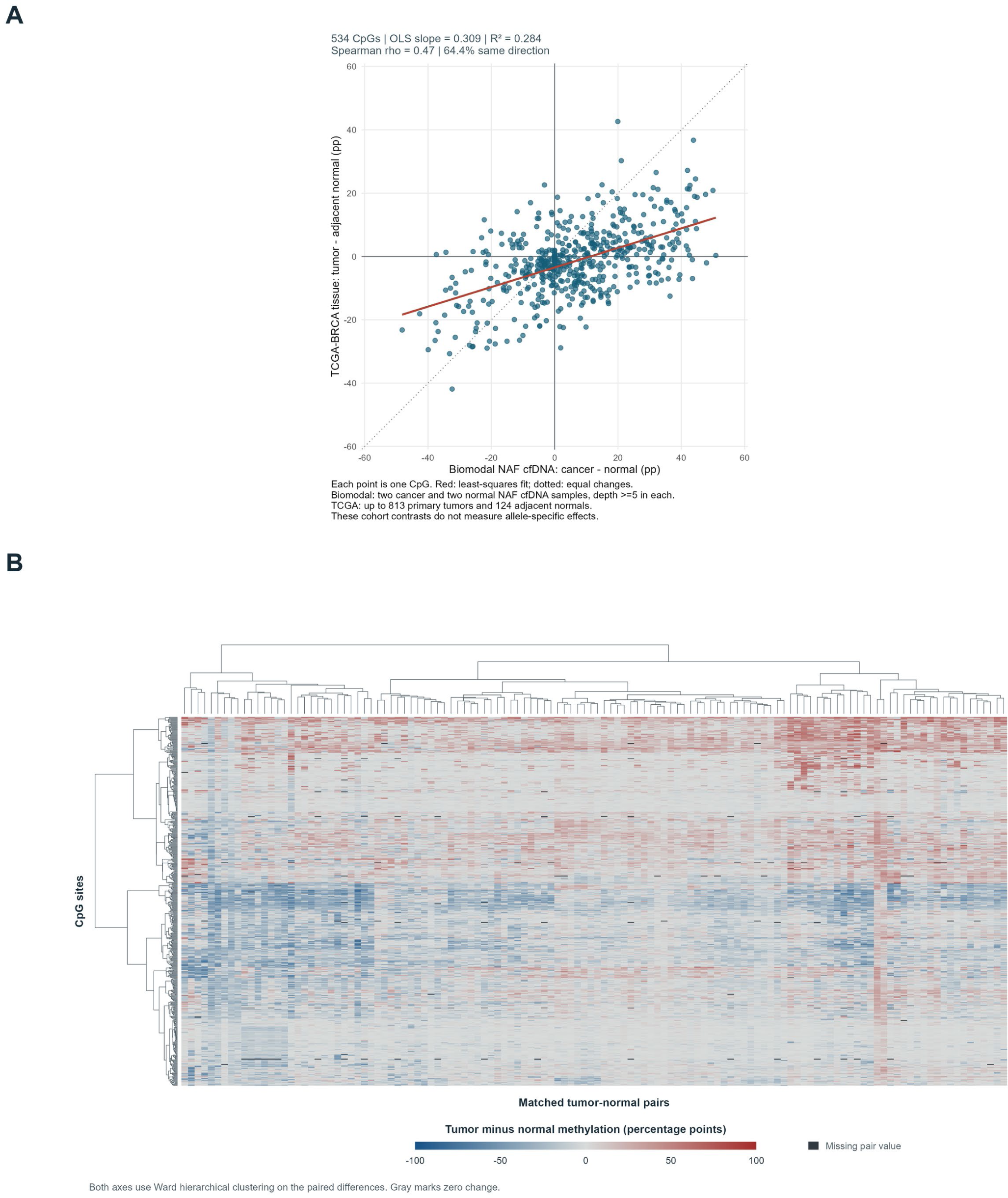
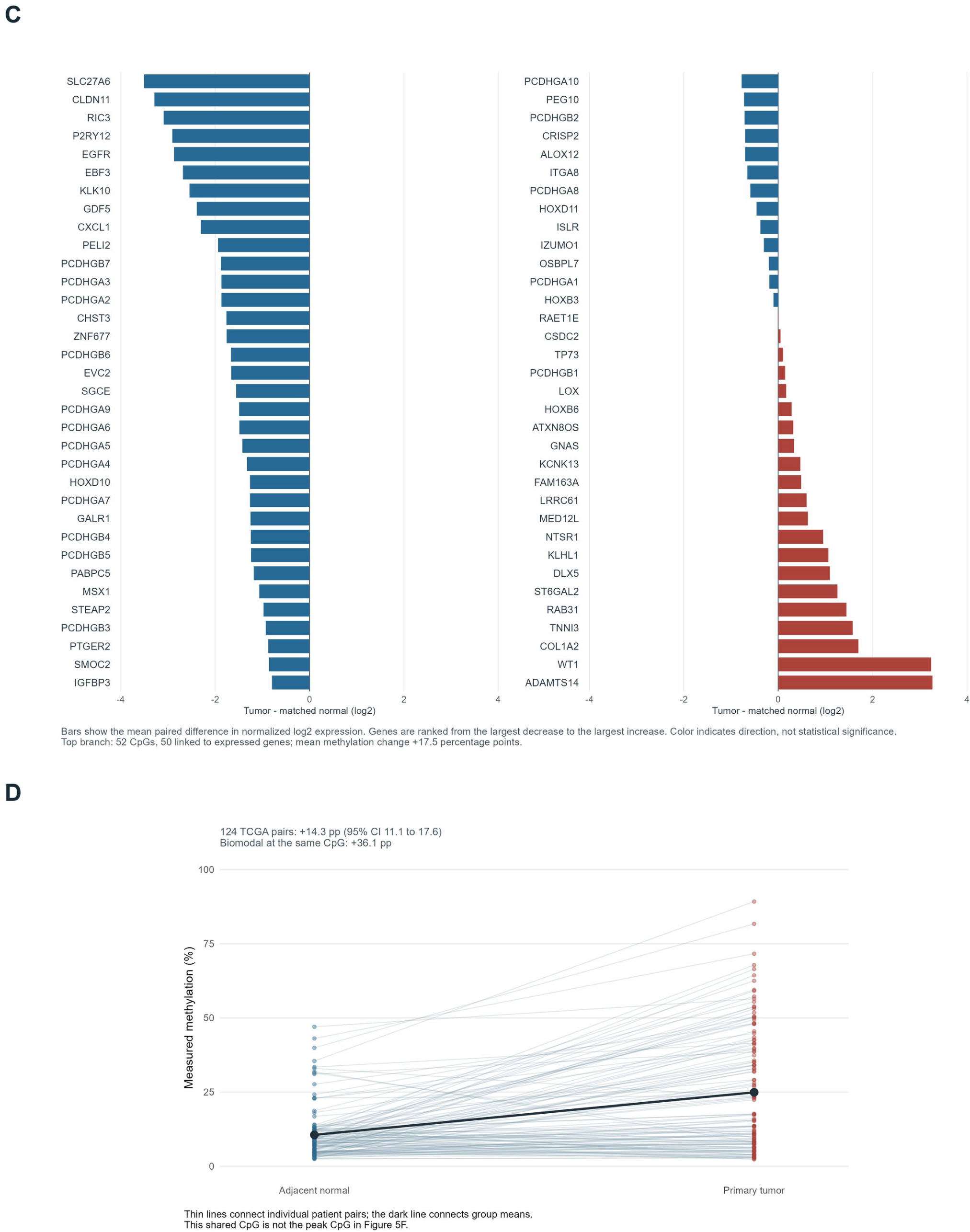
TCGA-BRCA comparison of Biomodal methylation findings. (A) Cross-cohort tumor/cancer-minus-normal methylation at CpGs matched by GRCh38 coordinate within 250 bp (534 CpGs) of a significant ASM SNV. The red line shows the least-squares fit. (B) Paired tumor-minus-adjacent-normal methylation of the 534 shared CpGs across 124 TCGA-BRCA patients. Ward hierarchical clustering was applied to both axes. (C) Ranked mean paired log2 expression changes for 68 genes annotated to CpGs in the 52-CpG top methylation-gain subcluster, using the 105 patients with both RNA-seq and methylation pairs. (D) Paired TCGA methylation of HOXD13 cg07175883, the only plotted Figure 5F CpG present in the TCGA archive. This site is not the Figure 5F peak. Thin lines show individual patient pairs; the dark line connects group means.

The paired methylation heatmap comprised 534 CpGs and 124 TCGA tumor-normal pairs (Figure 6B). The small top branch contained 52 CpGs with mean tumor-higher methylation of 17.5 percentage points. Fifty CpGs mapped to 68 genes with expression data. In the 105 patients with both modalities paired, 47 of those genes had lower expression in tumor, including 44 at FDR < 0.05; 21 had higher expression (Figure 6C). This pattern is consistent with an inverse relationship at selected loci, not evidence that methylation caused the expression differences.

At cg07175883 near HOXD13, the only Figure 5F CpG covered in the TCGA archive, methylation was 14.3 percentage points higher in tumor across 124 pairs (95% CI, 11.1-17.6); the NAF pilot difference at the same CpG was +36.1 points (Figure 6D). This shared CpG was not the peak CpG shown in Figure 5F. The comparison does not establish carriage of the HOXD13 deletion or replicate an alternate-versus-reference effect.

## 4 Discussion

This four-sample proof-of-concept study shows that linked sequence and modC measurements can be recovered from low-input NAF cfDNA and used to examine allele-specific methylation at covered loci. Genome-wide depth was shallow, but the deep-sequencing data provided enough depth to examine local methylation patterns at covered CpGs. The largest and clearest within-library effect was the more negative alternate-minus-reference methylation observed at CpG-loss loci compared with CpG-gain loci. Disruption of a CpG removes the local substrate for modification, whereas a newly created CpG need not be methylated in all cellular contexts. The observed asymmetry does not, by itself, distinguish cancer from normal.

Shared-site profiling also highlighted local cancer-higher methylation at several loci. The IFNL4 window exemplified sustained separation among the representative windows, and the HOXD13 region contained multiple higher-methylation CpGs in the cancer libraries. Candidate windows were chosen from the discovery set and pooled read counts are not evidence of patient-level replication. The variant-level and gene-level rankings likewise use read-depth proxies rather than independent carriers. AlphaGenome 2 predictions prioritize experiments but do not validate a particular transcription-factor mechanism or establish that the candidate alleles are somatic.

The TCGA comparison adds external evidence at the level of tissue methylation. Agreement at shared CpGs was partial, as expected when contrasting NAF cfDNA with bulk breast tissue and using distinct assays. The exact-site agreement at cg07175883 near HOXD13 provides a locus-level example; the broader enrichment of decreased expression in the top methylation-gain subcluster illustrates a related tissue signal. Neither comparison measures an allele-specific effect, documents the same variant in TCGA patients, or establishes methylation-mediated transcriptional repression.

The design established technical feasibility but did not test diagnostic performance or reproducibility across patients. The main limitations were the small sample size, variable read yield, sparse genome-wide depth, and absence of matched blood and tumor genotypes or technical replicates. The least-squares and rank summaries also treat CpGs as markers rather than independent patient observations, and some CpGs share gene annotations. Public array coverage constrained exact-site comparisons. A larger prospectively defined cohort with standardized NAF collection, matched blood and tumor tissue, and detailed clinical covariates would permit participant-level testing and orthogonal confirmation of linked genetic and methylation effects.

## 5 Conclusions

This study provides proof of concept that biomodal sequencing can recover linked genetic and modified-cytosine information from NAF cfDNA. CpG loss was associated with larger negative allele-specific methylation differences than CpG gain, and TCGA-BRCA tissue showed partial agreement with pilot methylation differences at shared CpGs. These results nominate loci for confirmation in larger, independent cohorts. They do not establish diagnostic utility or show that the variants caused the observed methylation changes.

## Declarations

### Ethics approval and consent to participate

This analysis used four archived nipple aspirate fluid specimens from an established biorepository. The Texas A&M University Institutional Review Board determined that the use of de-identified banked specimens did not constitute human subjects research; informed consent was reported as not applicable for that study.

### Data and code availability

The external comparison used the NCI Genomic Data Commons TCGA-BRCA methylation archive, the GRCh38 HM450 probe annotation, and the UCSC Xena TCGA-BRCA HiSeqV2 RNA-seq matrix described in Methods. The Biomodal sequencing data are available upon request.

## Acknowledgments

We acknowledge the Rigor and Reproducibility Core at the Texas A&M Institute of Biosciences and Technology for supporting the related NAF research.

## Disclaimer

The views expressed are those of the authors and do not necessarily reflect official positions of the U.S. Department of Health and Human Services, the National Institutes of Health, the National Cancer Institute, or its Division of Cancer Prevention.

Supplementary material is provided in a separate Word file and includes Table S1 and Figures S1-S3.

