## Supplemental Materials for "Integrated Genetic and Methylation Profiling of Nipple Aspirate Fluid Cell-Free DNA"

#### Supplementary Table S1. HIGH-impact cancer-enriched gene burden

All 55 genes with an exploratory depth-proxy odds ratio greater than 1 are shown, including the 26 genes with OR greater than 14 highlighted in Figure 4C,D.

| Rank | Gene | Cancer depth proxy | Normal depth proxy | Odds ratio | Fisher P |
|---|---|---|---|---|---|
| 1 | ACVR1 | 24 | 0 | 49.24 | 1.16e-07 |
| 2 | CAD | 19 | 0 | 39.15 | 3.75e-06 |
| 3 | CDH2 | 15 | 0 | 31.09 | 6.04e-05 |
| 4 | GNA12 | 13 | 0 | 27.07 | 2.42e-04 |
| 5 | CPS1 | 12 | 0 | 25.06 | 4.85e-04 |
| 6 | ERCC1 | 12 | 0 | 25.06 | 4.85e-04 |
| 7 | GRM3 | 12 | 0 | 25.06 | 4.85e-04 |
| 8 | KDM4C | 12 | 0 | 25.06 | 4.85e-04 |
| 9 | NTRK1 | 12 | 0 | 25.06 | 4.85e-04 |
| 10 | PMS1 | 12 | 0 | 25.06 | 4.85e-04 |
| 11 | BACH2 | 10 | 0 | 21.04 | 1.94e-03 |
| 12 | FES | 10 | 0 | 21.04 | 1.94e-03 |
| 13 | HEY1 | 10 | 0 | 21.04 | 1.94e-03 |
| 14 | MAGI2 | 10 | 0 | 21.04 | 1.94e-03 |
| 15 | PLK2 | 10 | 0 | 21.04 | 1.94e-03 |
| 16 | PTPN1 | 10 | 0 | 21.04 | 1.94e-03 |
| 17 | SUFU | 10 | 0 | 21.04 | 1.94e-03 |
| 18 | TLE2 | 10 | 0 | 21.04 | 1.94e-03 |
| 19 | CCND1 | 9 | 0 | 19.03 | 3.89e-03 |
| 20 | PRKAR1A | 9 | 0 | 19.03 | 3.89e-03 |
| 21 | BCL2L11 | 28 | 10 | 2.72 | 5.02e-03 |
| 22 | CSF1R | 8 | 0 | 17.03 | 7.79e-03 |
| 23 | LTK | 8 | 0 | 17.03 | 7.79e-03 |
| 24 | MSN | 8 | 0 | 17.03 | 7.79e-03 |
| 25 | NUP93 | 8 | 0 | 17.03 | 7.79e-03 |
| 26 | PARP1 | 8 | 0 | 17.03 | 7.79e-03 |
| 27 | PDS5B | 8 | 0 | 17.03 | 7.79e-03 |
| 28 | MTAP | 22 | 8 | 2.65 | 1.60e-02 |

| Rank | Gene | Cancer depth proxy | Normal depth proxy | Odds ratio | Fisher P |
|---|---|---|---|---|---|
| 29 | FOXN4 | 18 | 8 | 2.18 | 7.51e-02 |
| 30 | HRAS | 14 | 6 | 2.23 | 1.15e-01 |
| 31 | NFATC2 | 19 | 10 | 1.86 | 1.35e-01 |
| 32 | U2AF2 | 24 | 14 | 1.69 | 1.43e-01 |
| 33 | MAD2L2 | 26 | 16 | 1.61 | 1.63e-01 |
| 34 | SYK | 26 | 16 | 1.61 | 1.63e-01 |
| 35 | EPHB4 | 13 | 6 | 2.08 | 1.67e-01 |
| 36 | SND1 | 20 | 12 | 1.64 | 2.15e-01 |
| 37 | KDR | 12 | 6 | 1.93 | 2.37e-01 |
| 38 | AGO2 | 28 | 20 | 1.39 | 3.11e-01 |
| 39 | MERTK | 14 | 9 | 1.53 | 4.04e-01 |
| 40 | PRSS1 | 25 | 19 | 1.31 | 4.50e-01 |
| 41 | TP53 | 10 | 6 | 1.62 | 4.54e-01 |
| 42 | SIX1 | 18 | 13 | 1.37 | 4.72e-01 |
| 43 | DDX3X | 12 | 8 | 1.47 | 5.03e-01 |
| 44 | HLA-A | 12 | 8 | 1.47 | 5.03e-01 |
| 45 | PTPRB | 22 | 17 | 1.29 | 5.22e-01 |
| 46 | EPCAM | 8 | 5 | 1.55 | 5.81e-01 |
| 47 | WWTR1 | 8 | 5 | 1.55 | 5.81e-01 |
| 48 | EBF1 | 20 | 16 | 1.24 | 6.17e-01 |
| 49 | SETBP1 | 12 | 9 | 1.32 | 6.63e-01 |
| 50 | IGF1R | 8 | 6 | 1.31 | 7.90e-01 |
| 51 | ETS1 | 12 | 10 | 1.19 | 8.32e-01 |
| 52 | RALGDS | 12 | 10 | 1.19 | 8.32e-01 |
| 53 | TBL1XR1 | 9 | 8 | 1.12 | 1.00e+00 |
| 54 | CDH11 | 10 | 9 | 1.11 | 1.00e+00 |
| 55 | BARD1 | 26 | 25 | 1.04 | 1.00e+00 |

The comparison included QC-retained primary SnpEff HIGH-impact calls in cancer-panel genes. 1000 Genomes matches were retained. Fisher tests used a synthetic denominator of 5,000 per group; ORs use a 0.5 continuity correction. Depth proxies are not patient carrier counts. OR greater than 1 defines direction only.

### Supplementary Figure S1

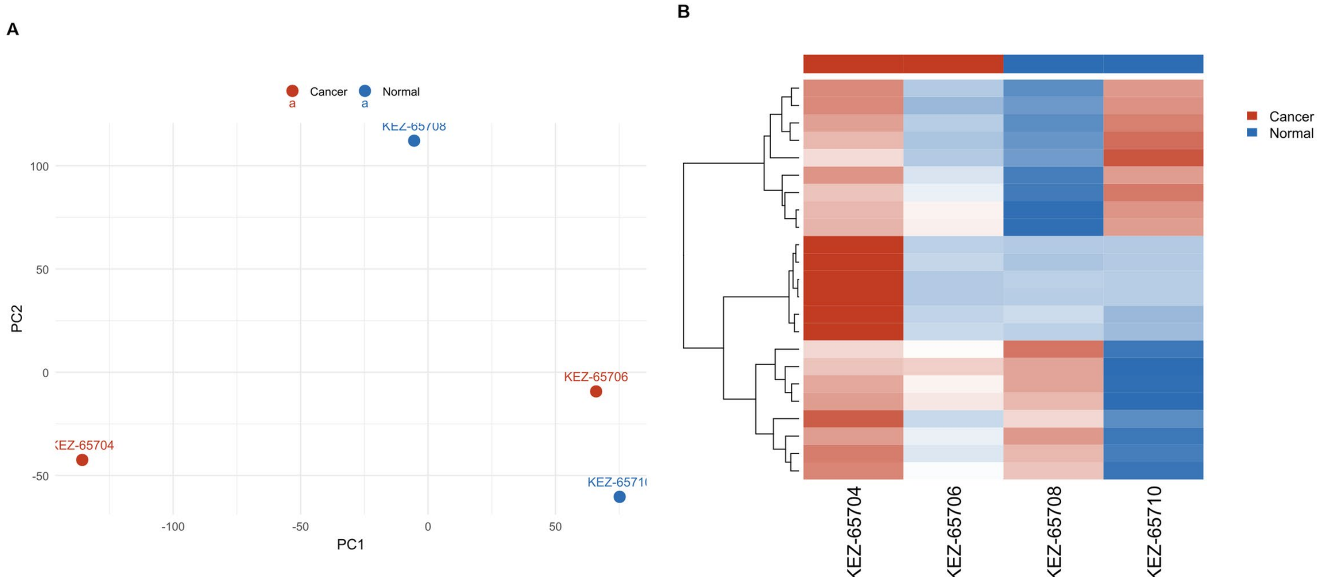


Supplementary Figure S1. Shared-site methylation structure. (A) Principal component analysis of shared CpG sites with nonzero variance. (B) Heatmap of the top row cluster from the 100 most variable shared CpG loci. Cancer samples are marked in red and normal samples in blue; the heatmap is exploratory because the cohort contains two samples per group.

### Supplementary Figure S2

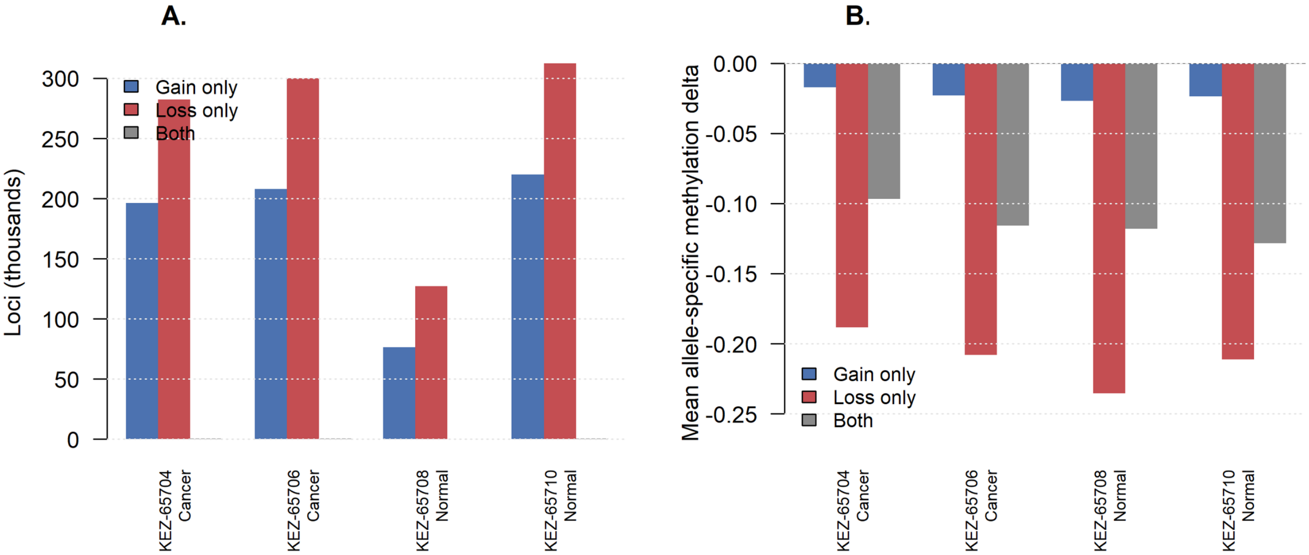


Supplementary Figure S2. CpG gain or loss and allele-specific methylation change. (A) Numbers of gain-only, loss-only, and dual-category loci by sample. (B) Mean methylation delta, defined as alternate-allele modified fraction minus reference-allele modified fraction. Loss-only loci show substantially more negative deltas than gain-only loci in all four samples.

### Supplementary Figure S3

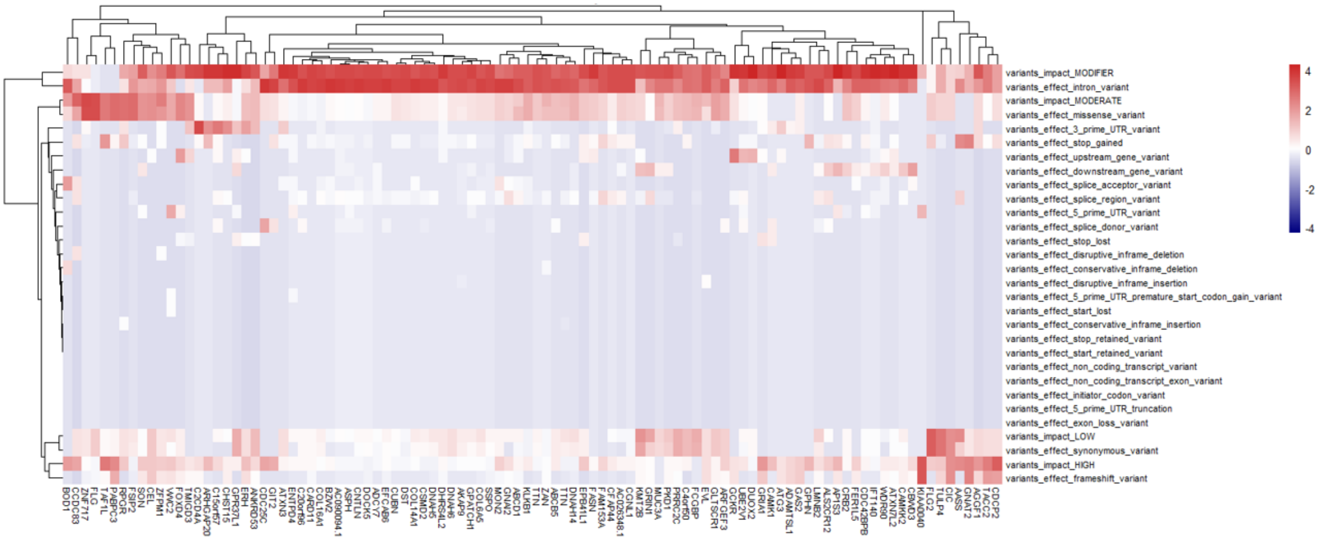


Supplementary Figure S3. Exploratory gene-by-variant-effect heatmap derived from SnpEff annotations. Red and blue indicate positive and negative standardized gene scores, respectively; pale grey indicates no or near-zero change. This panel summarizes variant-effect annotations and is not a gene-expression heatmap.
